# Evaluation of Outpatient Antibiotic Prescribing Patterns Using the 2023 WHO AWaRe Classification in a Tertiary Care Teaching Hospital in Sana’a, Yemen: A Cross-Sectional Study

**DOI:** 10.64898/2026.12.02.26369545

**Authors:** Butheina Abdul-Wally Alamrani, Ahlam Abdulmalik Esmail, Jamal M. Dammona, Gamil Taher Abdul Mughni, Ibrahim Hasan Alsubol, Maha Abdulaziz

**Affiliations:** Department of Pharmacology, Faculty of Medicine and Health Sciences, University of Science and Technology, Sana’a, Yemen; Department of Pediatrics, Faculty of Medicine and Health Sciences, University of Science and Technology, Sana’a, Yemen; Department of Pharmacology, Faculty of Medicine, Misurata University, Misurata, Libya; Department of Medical Microbiology and Clinical Immunology, Faculty of Laboratory Medicine, 21 September University for Medical and Applied Sciences, Sana’a, Yemen; Department of Microbiology, Faculty of Medicine and Health Sciences, University of Science and Technology, Sana’a, Yemen; Department of Gynecology and obstetrics, Faculty of Medicine and Health Sciences, University of Science and Technology, Sana’a, Yemen

**Keywords:** Antimicrobial Resistance, Antimicrobial Stewardship, WHO AWaRe Classification, WHO/INRUD Prescribing Indicators, Drug Utilization, Pediatrics, Yemen

## Abstract

**Background and Aims:** Antimicrobial resistance (AMR) is an huge global public health problem that affects conflict-affected low- and middle-income countries (LMICs) such as Yemen. The World Health Organization (WHO) Access, Watch, Reserve (AWaRe) classification is an essential framework for antimicrobial stewardship (AMS) and monitoring prescribing pattern. This study aimed to evaluate outpatient antibiotic prescribing patterns at a tertiary care teaching hospital in Sana’a, Yemen, using the WHO/International Network for Rational Use of Drugs (INRUD) core prescribing indicators and the 2023 WHO AWaRe classification.

**Methods:** A retrospective, cross-sectional study was conducted across all outpatient departments of the Science and Technology Hospital in Sana’a, Yemen, All patient encounters from December 1 to December 31, 2022 were included. Prescriptions were studied using the WHO/INRUD core prescribing indicators and and also according to the 2023 WHO AWaRe classification (WHO/MHP/HPS/EML/2023.04). Discrepancy in AWaRe prescribing pattern between pediatric (<18 years) and non-pediatric (≥18 years) patients were evaluated using Pearson’s Chi-square (*χ*2) test and odds ratios (OR).

**Results:** A total of 10,686 outpatient encounters and 27,533 prescribed drug, of which 4,333 (15.7% of all prescribed medications) were systemic antibiotics. According to WHO/INRUD polypharmacy, an average of 2.58 drugs per encounter (vs. the WHO standard of <2.0), however low rates of generic prescribing (5.0% vs. 100%) and suboptimal prescribing from the National Essential Medicines List (76.0% vs. 100%), while injections accounted for 10.0% (within the <20% threshold). Among the 4,333 prescribed antibiotics (comprising 4,273 AWaRe-classified prescriptions and 60 [1.4%] unclassified prescriptions), 2,443 (56.4% of total; 57.2% of classified belonged to the Access group, falling short of the WHO global target of ≥60%. A substantial 1,772 prescriptions (40.9% of total; 41.5% of classified were from the Watch group, 38 (0.9%) were from the Reserve group, and 20 (0.5%) were Not Recommended. In subgroup analysis, Watch group prescribing was significantly higher in pediatric patients (64.5%, 236/366) compared to non-pediatric patients (38.7% of total, 1,536/3,967; 39.3% of classified, 1,536/3,907; *χ*2=86.29, *p*<0.0001, OR=2.80).

**Conclusion:** Outpatient prescribing in this tertiary center is characterized by a deficit, by an over-use of broad-spectrum Watch group antibiotics—particularly among children, who had nearly three-fold higher odds of receiving Watch agents—combined with polypharmacy and absent of generic prescribing. Urgent interventions, prescriber education, and regulatory enforcement of national essential medicine policies are required to curb AMR in Yemen.

## INTRODUCTION

Antimicrobial resistance (AMR) is one of the important public health problem. As pathogenic microorganisms increasingly acquire resistance to first-line antimicrobial drugs.^1,2^ The primary cause of this problem is the inappropriate and over use of antimicrobials in healthcare system.^2,3^ Consequently, the implementation of antimicrobial stewardship (AMS) has become an urge component of global health system.^1,3^

The clinical and economic burden of AMR falls on low- and middle-income countries (LMICs).^1,4^ These countries have a higher prevalence of infectious diseases while working under low healthcare resource, limited diagnostic microbiology capacity, and low pharmaceutical regulatory frameworks.^4,5^ Surveillance studies across LMICs have documented patterns of irrational prescribing, having the antibiotics among the most frequently overprescribed and misused drug. ^4− 6^ Many factors contribute to these practices, including empirical broad-spectrum prescribing , diagnostic uncertainty, patient expectations, and commercial promotional that influence prescription .^5,6^ Furthermore, the availability of over-the-counter antibiotics in community pharmacies across LMICs leads to multidrug-resistant (MDR) pathogens.^6^

To support AMS programs from the facility level to national policy, the World Health Organization (WHO) introduced the Access, Watch, Reserve (AWaRe) classification framework in 2017 and subsequently expanded it in the 2022 WHO AWaRe Antibiotic Book and the 2023 classification update.^3,7,8^ The AWaRe framework classify antibiotics into four categories based on their clinical utility, spectrum, and resistance:^3,7^

- **Access group antibiotics** are narrow-spectrum agents recommended as first- or second-choice empirical therapies for common clinical infectious diseases. They offer high clinical efficacy with lower resistance.^3,7^
- **Watch group antibiotics** a broader-spectrum antimicrobials that have a higher risk for resistant. Their use need monitoring and stewardship programs.^3,7,8^
- **Reserve group antibiotics** last therapeutic options reserved for confirmed life-threatening infections caused by MDR pathogens under strict clinical monitoring .^3,7^
- **Not Recommended antibiotics** include fixed-dose combinations of multiple broad-spectrum antimicrobials that lack evidence-based clinical advantage and pose heightened risks of toxicity and resistance selection.^7^

The WHO has established a global target requiring that at least 60% (≥60%) of total antibiotic consumption be derived from the Access group.^3,7^

Yemen, under an armed conflict, have a critically under-documented AMR problem.^6,9^ The ongoing conflict has detoriated the national healthcare infrastructure, decrease the infection prevention and control programs, microbiological surveillance, and pharmaceutical supply chain regulation.^6,9^ an increased burdene on hospitals leading to a shortages of diagnostic materials and trained personnel, while widespread malnutrition and the decrease of clean of water supply, and hygiene.^1,6^ In this environment, rational antibiotic use is compromised.^6^

Recent microbiological studies from Yemen highlight the clinical unregulated antimicrobial use. ^9−11^ High rates of multidrug resistance have been documented among Gram-negative and Gram-positive pathogens in Sana’a and Aden, ^9−11^ including resistance profiles among nosocomial and environmental *Pseudomonas aeruginosa* isolates^10^ and high cephalosporin resistance among clinical *Staphylococcus aureus* isolates.^11^ Although earlier evaluations in Yemen identified widespread polypharmacy and broad-spectrum antibiotic overuse,^2,5^ recent data evaluating outpatient prescribing against the updated 2023 WHO AWaRe framework are lacking.

the acceleration AMR in Yemen and the standardized stewardship baseline data, this study aimed to evaluate outpatient antibiotic prescribing patterns at a tertiary care teaching hospital in Sana’a using both the WHO/International Network for Rational Use of Drugs (INRUD) core prescribing indicators and the 2023 WHO AWaRe classification. Emphasizing prescribing quality between pediatric and non-pediatric populations to establish an evidence base for targeted institutional AMS interventions.

## MATERIALS AND METHODS

### Study Design, Setting, and Period

A retrospective, cross-sectional, observational study was conducted to evaluate outpatient medication and antibiotic prescribing patterns. The study was carried out across all outpatient departments of the Science and Technology Hospital, a tertiary care teaching hospital in Sana’a, Yemen. Covering all outpatient encounters recorded over a one-month winter period from December 1, 2022, to December 31, 2022.

### Study Population and Data Collection

The study population comprised all patients who attended any outpatient clinic at the hospital during the study period. Prescription records were systematically extracted from the hospital’s electronic medical records and outpatient pharmacy database. Patient ages ranged from 7 to 71 years. Also patient demographics (age and sex), total number of prescribed medications per encounter, generic versus trade/brand drug naming, inclusion of prescribed drugs in Yemen’s National Essential Medicines List (EML), presence of injectable formulations, and AWaRe category of all prescribed systemic antibiotics were recorded.

### Data Analysis Frameworks

#### 1. WHO/INRUD Core Prescribing Indicators

Overall outpatient prescribing practices were evaluated using the five standardized core prescribing indicators established by the WHO and INRUD: ^12− 14^

1. **Average number of drugs prescribed per encounter**
2. **Percentage of encounters with an antibiotic prescribed**
3. **Percentage of encounters with an injection prescribed**
4. **Percentage of drugs prescribed by generic name**
5. **Percentage of drugs prescribed from the National Essential Medicines List (EML)**

#### 2. 2023 WHO AWaRe Classification

All prescribed antibiotics were categorized into the **Access, Watch, Reserve**, or **Not Recommended** groups in accordance with the 2023 WHO AWaRe classification.^7^

### Statistical Analysis

Data were tabulized and analyzed using descriptive statistics. Categorical variables (patient sex, WHO/INRUD indicator compliance, and AWaRe categories) were summarized as frequencies (*n*) and percentages (%), while continuous variables were expressed as means.

A subgroup analysis was performed to compare AWaRe antibiotic prescribing distributions between the pediatric population (defined as patients aged <18 years) and the non-pediatric population (patients aged ≥18 years).

Pearson’s Chi-square (*χ*2) test of independence was used to assess overall distributional differences across AWaRe categories (df=3), and a 2×2 Chi-square test with odds ratio (OR) was computed to evaluate the relative odds of Watch group antibiotic prescribing in pediatric versus non-pediatric outpatients. A two-tailed *p*-value <0.05 was considered statistically significant.

## RESULTS

### General Prescription and Patient Characteristics

During the one-month study period, a total of 10,686 outpatient encounters were reviewed, resulting in the prescription of 27,533 individual prescribed drug. The patient population showed an equal sex distribution, comprising 51.0% female and 49.0% male patients, with recorded ages ranging from 7 to 71 years. Out of all 27,533 prescribed medications, 4,333 items (15.7%) were systemic antibiotics.

### Adherence to WHO/INRUD Core Prescribing Indicators

Evaluation of outpatient prescribing practices against the WHO/INRUD core indicators revealed substantial deviations from international benchmarks (**Table 1**). The average number of medications prescribed per encounter was 2.58 (27,533/10,686), exceeding the WHO standard of <2.0 (range 1.6–1.8) and indicating a clear tendency toward polypharmacy. While the percentage of encounters involving an injection was 10.0%—complying with the WHO benchmark of <20%—adherence to cost-effective and rational drug selection policies was poor: only 5.0% of medications were prescribed by their generic (INN) name, and 76.0% were prescribed from Yemen’s National EML, both falling significantly short of the 100% WHO standard (**Table 1**). Systemic antibiotics accounted for 15.7% (4,333/27,533) of all prescribed drug items, corresponding to an upper bound of 40.5% (4,333/10,686) of outpatient encounters if each antibiotic prescription occurred in a distinct encounter (**Table 1**).

**Table 1:** Analysis of Outpatient Prescribing Patterns Using WHO/INRUD Core Indicators at the Science and Technology Hospital, Sana’a, Yemen (N = 10,686 Encounters; 27,533 Prescribed Drugs)

| **Prescribing Indicator** | **Observed Value** | **WHO/INRUD Optimal Standard (Benchmark)** |
|---|---|---|
| Average number of drugs per encounter | 2.58 (27,533 / 10,686) | 1.6 to 1.8 (less than 2.0) |
| Percentage of encounters with at least 1 antibiotic prescribed* | 40.5% (4,333 / 10,686);<br>antibiotics were 15.7% (4,333 / 27,533) of all prescribed drugs] | 20.0% to 26.8% (less than 30.0%) |
| Percentage of encounters with an injection prescribed | 10.0% | 13.4% to 24.1% (less than 20.0%) |
| Percentage of drugs prescribed by generic name | 5.0% | 100.0% |
| Percentage of drugs prescribed from the National EML | 76.0% | 100.0% |

EML, Essential Medicines List; INRUD, International Network for Rational Use of Drugs; WHO, World Health Organization.

### Overall Antibiotic Prescribing Patterns by 2023 WHO AWaRe Classification

Among the 4,333 systemic antibiotics prescribed, 4,273 (98.6%) were categorized into the four 2023 WHO AWaRe groups, while 60 prescriptions (1.4%) were unclassified (**Table 2, Figure 1**). Overall, 2,443 prescriptions (56.4% of total antibiotics; 57.2% of classified antibiotics belonged to the **Access** group, failing to meet the WHO minimum target of ≥60%. Conversely, a substantial 1,772 prescriptions (40.9% of total; 41.5% of classified belonged to the **Watch** group, reflecting heavy reliance on broad-spectrum agents with higher resistance potential. Prescriptions for **Reserve** group antibiotics accounted for 38 items (0.9%), and **Not Recommended** fixed-dose combinations accounted for 20 items (0.5%) (**Table 2**).

**Table 2:** Distribution of All Prescribed Outpatient Antibiotics by 2023 WHO AWaRe Classification (N = 4,333 Total; n = 4,273 AWaRe-Classified)

| **2023 WHO AWaRe Category** | **Total Prescriptions (n)\*** | **Percentage of Total Antibiotics (N = 4,333)** | **Percentage of Classified Antibiotics (n = 4,273)** | **WHO Target Benchmark** | **Most Frequently Prescribed Agents (ATC Code)** |
|---|---|---|---|---|---|
| Access Group | 2,443 | 56.4% | 57.2% | At least 60.0% | Amoxicillin/Clavulanic Acid ,Metronidazole ,Parenteral Ornidazole |
| Watch Group | 1,772 [ | 40.9% | 41.5% | Stewardship reduction target | Cefixime Azithromycin Ceftriaxone Cefuroxime Levofloxacin |
| Reserve Group | 38 | 0.9% | 0.9% | Last-resort only | Linezolid |
| Not Recommended | 20 | 0.5% | 0.5% | 0.0% (Avoid) | Spiramycin and Metronidazole fixed-dose combination |
| Unclassified / Other | 60 | 1.4% | Not applicable | Not applicable | Other unclassified outpatient antimicrobials |
| Total | 4,333 | 100.0% | 100.0% (n = 4,273) | — | — |

ATC, Anatomical Therapeutic Chemical classification; AWaRe, Access, Watch, Reserve.

**Figure 1:**
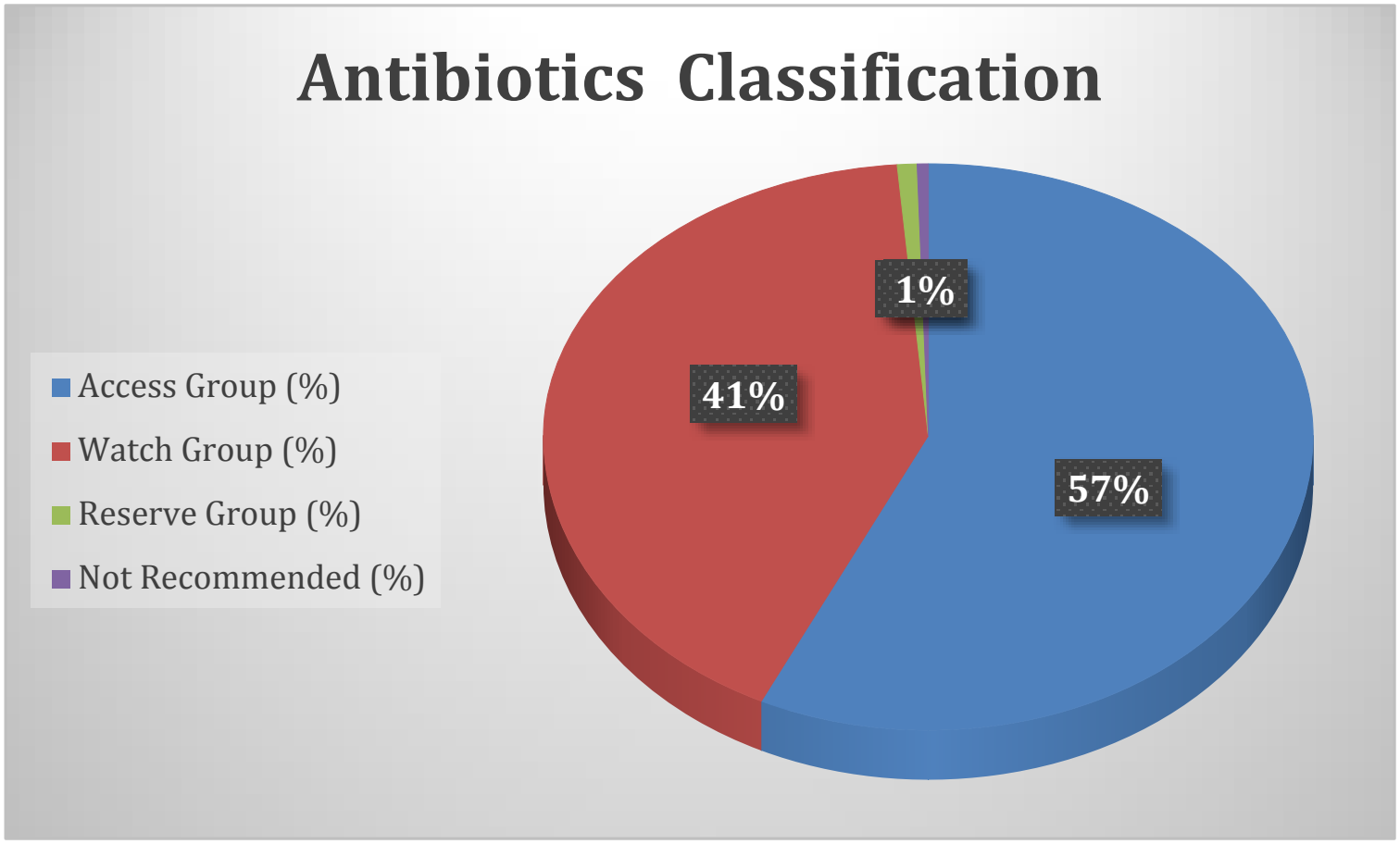
Distribution of Prescribed Outpatient Antibiotics by 2023 WHO AWaRe Category (n = 4,273 Classified Prescriptions)

The single most frequently prescribed antibiotic overall was the Access group beta-lactam/beta-lactamase inhibitor combination amoxicillin/clavulanic acid, which accounted for 23.0% (*n*≈997) of all antibiotic prescriptions.

### High-Risk Prescribing in the Pediatric Population

Subgroup analysis comparing pediatric outpatients (<18 years; *n*=366 antibiotic prescriptions) with non-pediatric outpatients (≥18 years; *n*=3,967 total, *n*=3,907 classified) revealed a highly significant divergence in prescribing quality (*χ*2=115.72, df=3, *p*<0.0001; **Table 3, Figure 2**). Among children, only 119 prescriptions (32.5%) were from the Access group, whereas nearly two-thirds (236 prescriptions; 64.5%) were from the Watch group. In contrast, Watch group antibiotics accounted for 38.7% (1,536/3,967) of total non-pediatric prescriptions (39.3% [1,536/3,907] of classified non-pediatric prescriptions). Pediatric outpatients had 2.80 times higher odds of being prescribed a Watch group antibiotic compared to non-pediatric outpatients (*χ*2=86.29, *p*<0.0001, OR=2.80). Additionally, Reserve group prescribing (linezolid) was more than four times higher proportionally in pediatric prescriptions (3.0%, 11/366) than in non-pediatric prescriptions (0.7%, 27/3,907) (**Table 3**). The predominant Watch group agents prescribed to children were cefixime, azithromycin, and cefuroxime.

**Table 3:** Comparison of 2023 WHO AWaRe Antibiotic Distribution in Pediatric (<18 Years) vs. Non-Pediatric (18 Years and Older) Outpatient Prescriptions.

| **2023 WHO AWaRe Category** | **Pediatric Prescriptions (n = 366), n (%)** | **Non-Pediatric Total Prescriptions (n = 3,967), n (%)** | **Non-Pediatric Classified Prescriptions (n = 3,907), n (%)** | **Statistical Comparison (Pediatric vs. Non-Pediatric Classified)** |
|---|---|---|---|---|
| Access Group | 119 (32.5%) | 2,324 (58.6%) | 2,324 (59.5%) | Chi-square = 115.72, df = 3,<br>p < 0.0001 |
| Watch Group | 236 (64.5%) | 1,536 (38.7%) | 1,536 (39.3%) | Chi-square = 86.29,<br>p > 0.0001, OR = 2.80 |
| Reserve Group | 11 (3.0%) | 27 (0.7%) | 27 (0.7%) | - |
| Not Recommended | 0 (0.0%) | 20 (0.5%) | 20 (0.5%) | - |
| Unclassified | 0 (0.0%) | 60 (1.5%) | Excluded from classified denominator | — |
| Total | 366 (100.0%) | 3,967 (100.0%) | 3,907 (100.0%) | — |

df, degrees of freedom; OR, odds ratio; *χ*2, Pearson's Chi-square test statistic.

**Figure 2:**
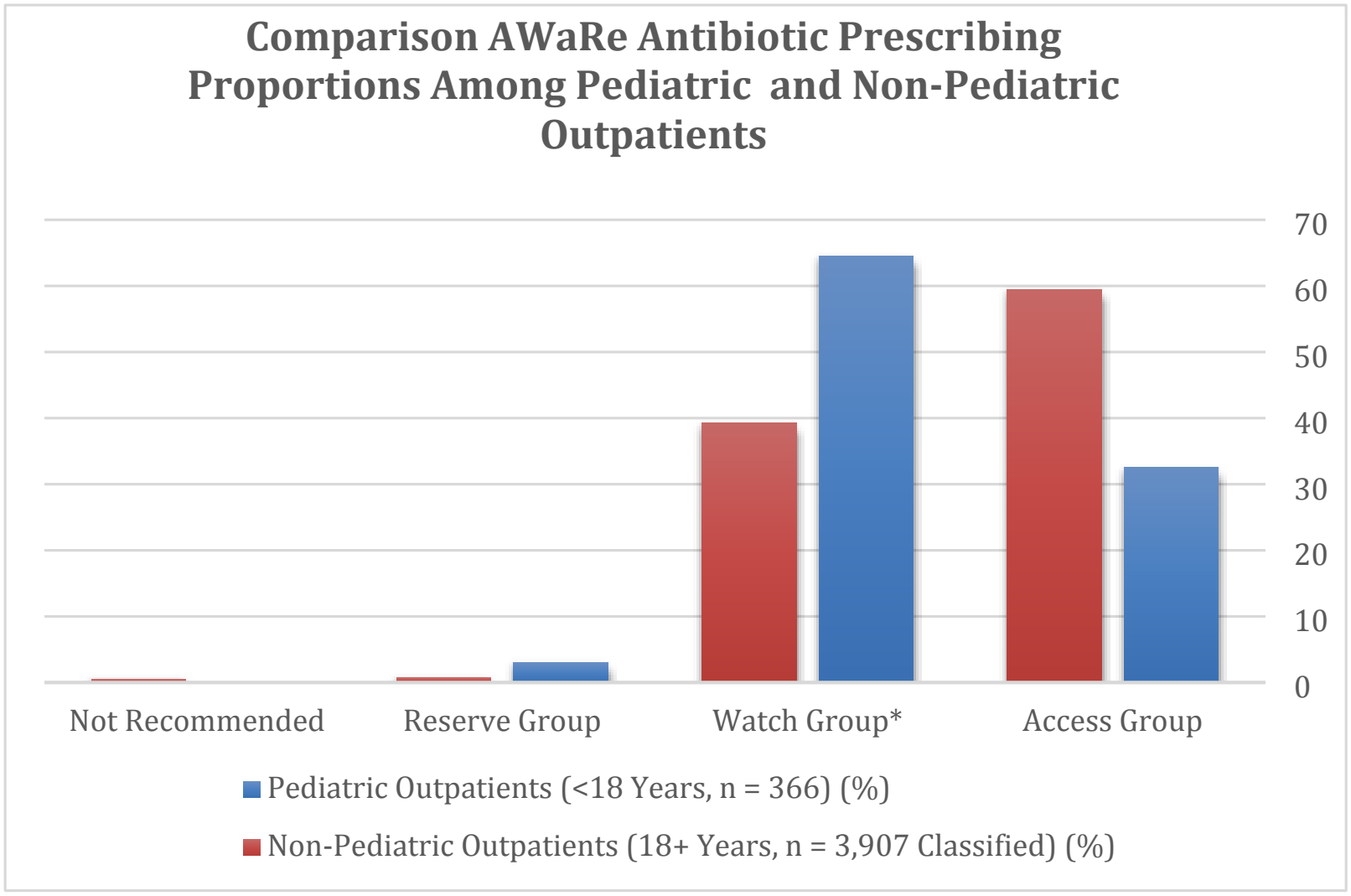
Comparison of 2023 WHO AWaRe Antibiotic Prescribing Proportions Between Pediatric (<18 Years, n = 366) and Non-Pediatric (18 Years and Older, n = 3,907 Classified) Outpatients.

## DISCUSSION

This study provides an evaluation of outpatient antibiotic prescribing practices at a tertiary care teaching hospital in Sana’a, Yemen, according to the WHO/INRUD core prescribing indicators and the 2023 WHO AWaRe classification. While systemic antibiotics represented 15.7% of all prescribed medications according to AWaRe classification shows a stewardship gap: Access group antibiotics accounted for less than the 60% WHO global threshold , whereas Watch group antibiotics constituted more than 40% of all outpatient antibiotic prescriptions.

The observed used on Watch category antimicrobials (40.9% of total antibiotics; 41.5% of classified antibiotics) corresponding with disturbing documentation in other hospital settings in Tanzania,^12^ Uganda,^13^ Eastern India,^15^ and Ethiopia.^14,16^ High outpatient use of third-generation cephalosporins (cefixime, ceftriaxone), second-generation cephalosporins (cefuroxime), macrolides (azithromycin), and fluoroquinolones (levofloxacin) is caused by many overlapping factors in resource-limited settings.^12,13,15^ Where microbiological diagnostics are either unavailable or financially inaccessible to outpatients, clinicians frequently utilize empirical broad-spectrum coverage to decrease the risk of treatment failure.^1,4,12^ Notably, the finding that all 38 prescriptions for the Reserve agent linezolid were guided by culture and susceptibility testing indicates that diagnostic microbiology methods exists within this tertiary teaching hospital, but is selectively utilized for refractory cases rather than routine outpatient stewardship.

The most alarming finding of our investigation is the high rate of Watch group prescribing among pediatric outpatients (64.5% vs. 39.3% in classified non-pediatric prescriptions; OR=2.80, *p*<0.0001), alongside a 3.0% rate of Reserve group prescribing in children. Comparable pediatric vulnerability has been observed in regional referral hospitals in Dar es Salaam, Tanzania, where pediatric departments exhibited the highest proportion of Watch antibiotic prescriptions (72.2%),^12^ as well as in pediatric outpatient audits in India^15,17^ and Sudan.^18^ Excessive exposure of children to broad-spectrum cephalosporins and macrolides carries high short- and long-term risk. Early disruption of the developing pediatric gut microbiome is associated with immunological and metabolic dysregulation, while high selective microorganism promotes nasopharyngeal and gastrointestinal colonization by extended-spectrum beta-lactamase (ESBL)-producing Enterobacterales and macrolide-resistant respiratory pathogens.^9,12,15^

Furthermore, the WHO/INRUD core prescribing indicators provide an important health-system context for these AWaRe patterns (**Table 1**). The combination of polypharmacy (2.58 drugs per encounter), an exceptionally low rate of generic prescribing (5.0%), and suboptimal adherence to the National EML (76.0%) reflects a weakly regulated pharmaceutical market in which prescribing decisions are highly influancesd by commercial brand promotion.^5,12,16^ Pharmaceutical marketing in private and non-governmental outpatient sectors used newer, branded, higher-margin broad-spectrum agents—predominantly belonging to the Watch group—causing financial and behavioral pattern against prescribing older, generic, narrow-spectrum Access antibiotics.^12,13^

Finally, these findings must be interpreted within the realities of Yemen’s ongoing conflict.^6,9^ A fragmented national health authority, disrupted medicine supply chains, absence of updated national standard treatment guidelines, and intense clinical workloads create an environment conducive to defensive, broad-spectrum empirical prescribing.^1,6,9^ Nevertheless, as one of the first large-scale audits (10,686 encounters) applying the updated 2023 WHO AWaRe framework in Sana’a, this study establishes an essential quantitative baseline for stewardship form.

## LIMITATIONS OF THE STUDY AND RECOMMENDATIONS

This study has several limitations that should be considered when interpreting the findings. First, the single-center design conducted within a private tertiary care teaching hospital in Sana’a. Second, the one-month cross-sectional audit conducted in December 2022 captures winter prescribing patterns—when acute respiratory tract infections peak. Despite these limitations, our findings support urgent, recommendations for policy and clinical practice:

## CONCLUSION

In conclusion, this large-scale evaluation of outpatient prescribing practices at a tertiary teaching hospital in Sana’a, Yemen, reveals critical deficits in rational medicine use and antibiotic stewardship. Prescribing was characterized by polypharmacy (2.58 drugs per encounter), near-absent generic prescribing (5.0%), suboptimal essential medicine adherence (76.0%), failure to achieve the WHO ≥60% Access antibiotic target, and a heavy reliance on broad-spectrum Watch group antibiotics— particularly among pediatric outpatients, where Watch agents accounted for 64.5% of prescriptions (OR=2.80, *p*<0.0001). Implementing targeted institutional AMS programs, enforcing generic and essential medicine policies, and adopting the WHO AWaRe treatment guidelines are urgent priorities to preserve antimicrobial efficacy and mitigate the escalating threat of AMR in Yemen.

## Data Availability

data will be submetted as needed

## Acknowledgements

The authors extend their sincere gratitude to the administration, medical records staff, and outpatient pharmacy team of the Science and Technology Hospital for facilitating data access for this study.

